# EASY-APP (Endoscopic Therapy versus Standard Antibiotic Treatment for Uncomplicated Acute Appendicitis): Study Protocol of a Multicenter, Prospective, Randomized, Open-Label, Blinded-End Point Trial

**DOI:** 10.64898/2026.12.03.26369616

**Authors:** Ke Zhan, Weihui Liu, Yang Bai, Shengtao Liao, Xin Zhang, Tianyu Liu, Yang Liu, Yuanzhi Wang, Ruizheng Zou, Peng Shi, Xiangrong Zhou, Zhechuan Mei, Duolao Wang, Liang Kang, Xin Yang

**Author notes:** **Correspondence to:** Prof. Xin Yang, Department of Gastroenterology, The First Affiliated Hospital of Chongqing Medical University, No. 1 Youyi Road, Yuzhong district, Chongqing 400016, China., Prof. Liang Kang, Department of General Surgery (Colorectal Surgery), Guangdong Provincial Key Laboratory of Colorectal and Pelvic Floor Diseases, Biomedical Innovation Center, The Sixth Affiliated Hospital, Sun Yat-sen University, No. 26 Yuancun Erheng Rd, Guangzhou, Guangdong 510655, China. These authors contributed equally (Ke Zhan, Weihui Liu, Yang Bai, Shengtao Liao). **Guarantor and Contact:** Prof. Xin Yang,. **Author contributions:** None. **Sponsor:** The First Affiliated Hospital of Chongqing Medical University. **Potential competing interests:** None to declare. **Ethics:** Approved by the Ethics Committee of the First Affiliated Hospital of Chongqing Medical University and local ethics committees at all participating centers.

## Abstract

**Introduction:** Although appendectomy has long been regarded as the gold standard treatment for uncomplicated acute appendicitis, accumulating evidence supports antibiotics as a feasible and safe alternative. However, over one-third of patients treated with antibiotics alone ultimately undergo appendectomy within 1 year due to initial non-response or recurrent episodes. Endoscopic retrograde appendicitis therapy (ERAT) is a novel endoscopic, appendix-preserving intervention that aims to directly irrigate the appendiceal lumen and relieve luminal obstruction, potentially enabling more patients to avoid appendectomy. This study aims to assess the efficacy and safety of the endoscopic therapy in patients with uncomplicated acute appendicitis.

**Methods and Analysis:** The Endoscopic Therapy versus Standard Antibiotic Treatment for Uncomplicated Acute Appendicitis (EASY-APP) trial is a multicenter, prospective, randomized, open-label, blinded-endpoint trial conducted in China. Those eligible patients are planned to be consecutively randomized in a 1:1 ratio to the experimental group (endoscopic therapy) or the control group (standard antibiotic therapy). The planned sample size is 490.

**Results:** The primary outcome is the treatment success rate at 1 year, defined as resolution of appendicitis following initial randomized treatment, with no recurrence during one-year follow-up. The primary safety outcome is the overall complication rate at 1 year. Secondary outcomes include resource utilization (hospital stay, sick leave, and cost-effectiveness), and patient-reported outcomes (pain intensity [Visual Analog Scale, 0–10], quality of life [European Quality Five-Dimension scale score], and symptom resolution time).

**Dissemination:** This trial will provide high-quality evidence regarding the efficacy and safety of endoscopic therapy in patients with uncomplicated acute appendicitis. The findings of the present study will be published in peer-reviewed journals.

**Trial Registration Number:** ChiCTR2300077218 (www.chictr.org.cn).

**CLINICAL PERSPECTIVE:** *What Is New?:*

- We initiated a large, multicenter, prospective, randomized, open-label, blinded-end point trial to give a high level of evidence of the efficacy and safety of endoscopic therapy for patients with uncomplicated acute appendicitis.

*What Are the Clinical Implications?:*

- This study represents a study protocol of a prospective, multicenter, open-label, blinded-end point trial that was conducted in China, which investigated the effects of endoscopic therapy among patients with uncomplicated acute appendicitis. If positive, this study could provide a significant change to the clinical management of patients with uncomplicated acute appendicitis who opt for conservative treatment.

## Introduction

Acute appendicitis is the most common abdominal surgical emergency worldwide, carrying an estimated individual lifetime risk of 7%∼8%.^1,2^ Each year, appendicitis imposes a substantial health and economic burden worldwide.^3-5^ For over 100 years, surgical removal of the appendix has been considered the definitive treatment for appendicitis. Although appendectomy is generally well tolerated, it requires general anesthesia and carries inherent surgical and anesthetic risks, with complications occurring in 3%∼10% of patients.^1,6,7^ Concerns about surgical trauma, postoperative complications, and recovery time have prompted increasing interest in nonoperative and appendix-preserving treatment strategies.^1,8^

Over the past three decades, this surgical dogma has been challenged. Several randomized trials and their long-term follow-up studies,^9-17^ together with meta-analyses,^18,19^ have shown that uncomplicated appendicitis can be safely managed without emergency appendectomy. Accordingly, some appendicitis guidelines have recommended an antibiotic-first strategy as a feasible and safe alternative to surgery for uncomplicated appendicitis.^20,21^ Nevertheless, concerns persist regarding the rapid rise in antimicrobial resistance worldwide^22^ and the high treatment failure rates, especially in patients with appendicoliths.^14,15,18^ More than one-third of patients receiving antibiotics as the initial treatment eventually undergo appendectomy within one year, including approximately 5∼10% who fail to respond initially and an additional 20∼40% who experience recurrent episodes requiring appendectomy.^9-19^ These treatment failures may be primarily attributed to the fact that antibiotics alone suppress the infection but do not address the underlying cause of appendicitis (eg, appendiceal obstruction triggered by appendicoliths, lymphoid hyperplasia),^1,23^ thereby leaving a persistent nidus that leads to initial nonresponse or recurrence and making it an unsatisfactory conservative treatment option.

Endoscopic Retrograde Appendicitis Therapy (ERAT) represents a novel conservative approach to appendicitis grounded in endoscopic techniques.^24,25^ Inspired by the principles of endoscopic retrograde cholangiopancreatography (ERCP), ERAT achieves its therapeutic goal by performing intubation of the appendiceal lumen under colonoscopy, followed by appendiceal lumen irrigation, appendicolith extraction (if present), and drainage.^24,25^ Compared with antibiotic therapy alone, ERAT offers a distinct theoretical advantage. It eliminates the underlying cause by relieving intraluminal obstruction, promptly reducing intraluminal pressure while also alleviating local inflammation, potentially improving initial treatment success and reducing recurrence.^23,24,26^ Preliminary clinical studies report encouraging results, with initial success rates exceeding 95% and recurrence rates below 10% during one-year follow-up, suggesting that approximately 90% of patients can avoid surgery, importantly, without compromising safety.^25-30^

Clinical experience with ERAT is growing in various regions, especially in China.^26^ However, to date, multicenter randomized controlled trial (RCT) data directly comparing the endoscopic therapy (ERAT plus adjunctive antibiotics) with the current standard conservative treatment (antibiotics alone) are still lacking. Therefore, we conducted the EASY-APP (Endoscopic Therapy versus Standard Antibiotic Treatment for Uncomplicated Acute Appendicitis) trial to determine whether ERAT plus adjunctive antibiotics is superior to standard antibiotic therapy alone in achieving treatment success within 1 year in selected patients with uncomplicated acute appendicitis. We hypothesize that ERAT plus adjunctive antibiotics will result in a significantly higher 1-year treatment success rate than standard antibiotic therapy alone, with an acceptable safety profile.

## METHODS AND DESIGN

### Study Design

The EASY-APP (Endoscopic Therapy versus Standard Antibiotic Treatment for Uncomplicated Acute Appendicitis) trial is a investigator-initiated, multicenter, randomized, open-label, superiority-trial with blinded endpoint assessment. The trial logo is shown in *Figure 1*. This trial was registered at www.chictr.org.cn (ChiCTR2300077218) and designed in compliance with the Declaration of Helsinki. This study was approved by the Human Research Ethics Committee of The First Affiliated Hospital of Chongqing Medical University and all participating centers. The protocol adhered to SPIRIT guidelines (Standard Protocol Items: Recommendations for Interventional Trials criteria). ^31,32^ This study included about 10 endoscopic centers across China. The key criterion for a qualifying participating center was ERAT capability, and all participating endoscopists should have experience with more than 6,000 colonoscopies and have performed at least 100 ERATs. The trial flowchart is shown in *Figure 2*.

**Figure 1.**
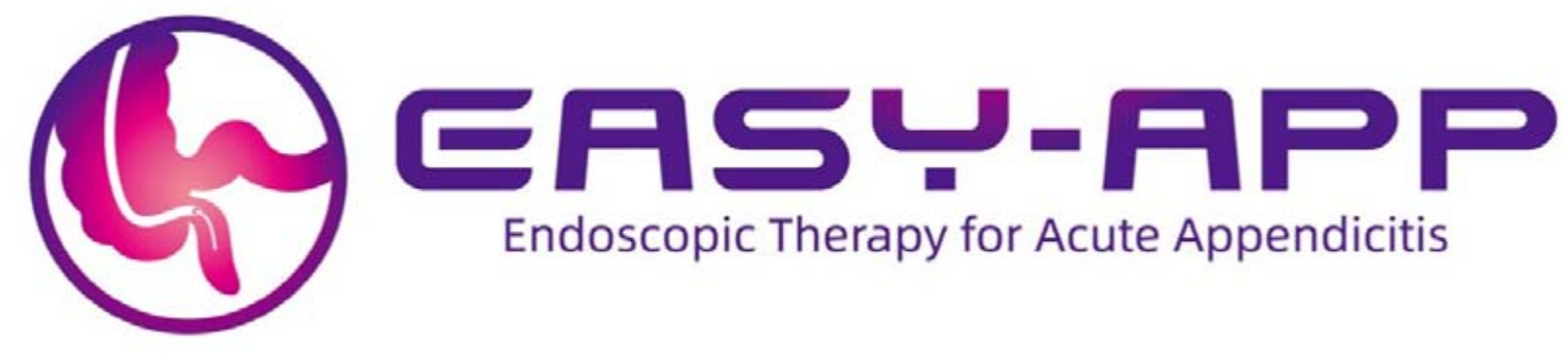
Trial logo. EASY-APP indicates Endoscopic Therapy versus Standard Antibiotic Treatment for Uncomplicated Acute Appendicitis.

**Figure 2.**
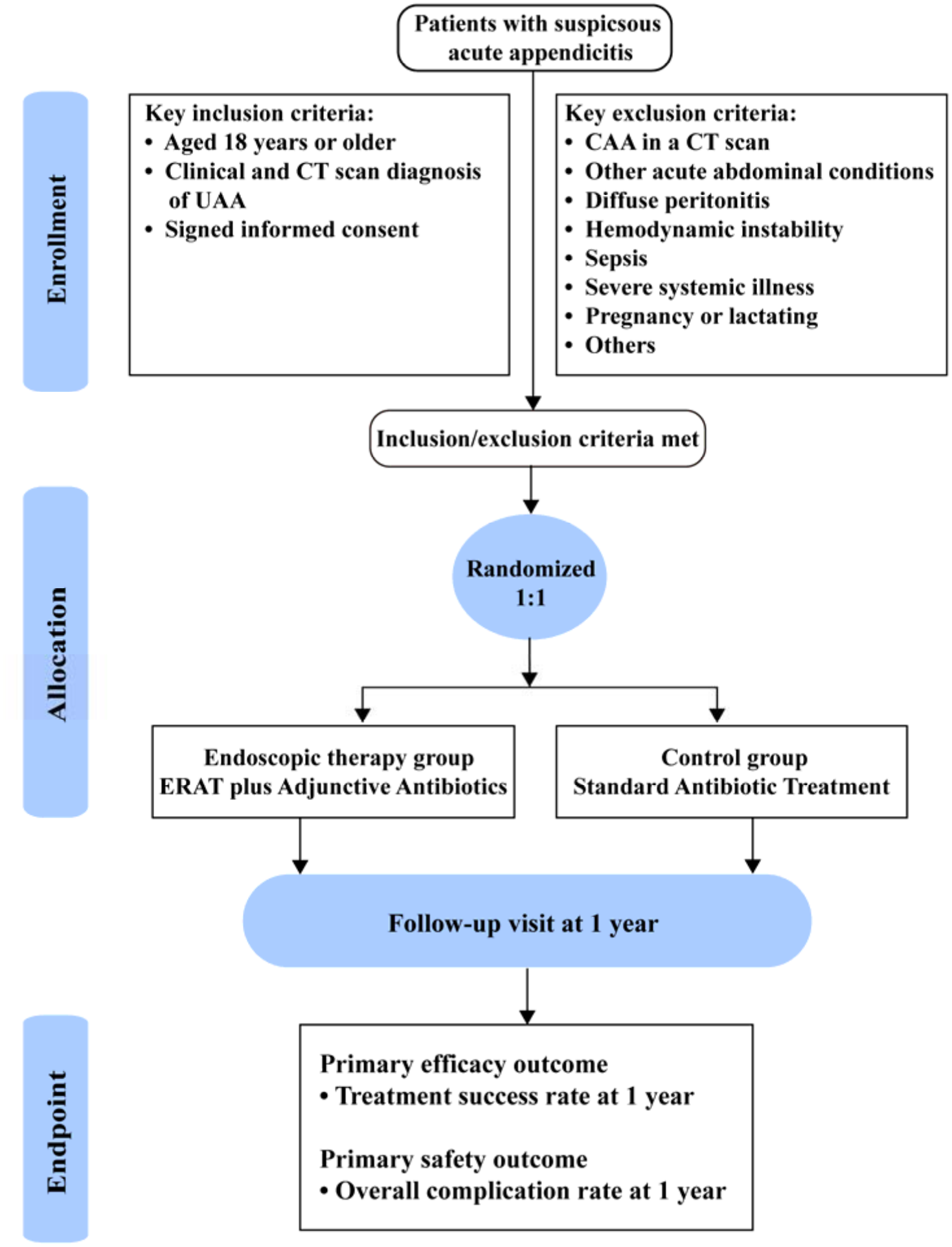
Study flowchart of EASY-APP. UAA, uncomplicated acute appendicitis; CAA, complicated acute appendicitis; CT, computerized tomography; ERAT, endoscopic retrograde appendicitis therapy.

### Participants

#### Inclusion criteria

Patients are eligible for enrollment if they meet all of the following criteria:

1. Age ≥18 years;
2. Uncomplicated acute appendicitis suspected based on clinical presentation and definitively diagnosed by abdominal CT imaging;
3. Signed informed consent.

#### Exclusion criteria

Patients are excluded if they meet any of the following criteria:

1. Complicated acute appendicitis on CT scan, defined as the presence of gangrene, perforation, periappendiceal abscess, or suspicion of an underlying neoplasm;
2. Patients with concurrent acute abdominal conditions, diffuse peritonitis, hemodynamic instability, or sepsis;
3. Severe systemic illness, eg, malignancy requiring active treatment (eg, chemotherapy), a medical condition requiring immunosuppressant medication;
4. Allergy to laxatives, contrast media, or iodine;
5. Women who are pregnant or in lactation;
6. Patients who are expected to be unable to cooperate or to give informed consent;
7. Allergy or contraindication to proposed antibiotic therapy;
8. Patients with a known inflammatory bowel disease (active) or intestinal tuberculosis.
9. Actively taking metformin;
10. Kidney insufficiency or serum creatinine value exceeding the upper reference limit;
11. Patients with another infection (e.g., pneumonia, urinary tract infection) that requires treatment with systemic antibiotics;
12. Patients with a known condition requiring chronic use of steroids or anticoagulants;
13. Participating in other clinical trials.

### Randomization

After confirming patient eligibility and obtaining written informed consent, randomization is immediately conducted. Eligible patients will be randomly assigned to the experimental group (endoscopic therapy) or the control group (standard antibiotic therapy) at a 1:1 ratio. Randomization will be performed via a computer-based system using a computer-generated allocation sequence prepared by an independent biostatistician not involved in the study conduct.

### Treatment

Patients in both treatment groups will receive antibiotics from the time of randomization. The treatment regimen of antibiotics will be determined by local physicians per the standards for treating appendicitis at the local center, guided by China’s Guiding Principles for Clinical Application of Antimicrobial Agents and intra-abdominal infection guidelines.^21,33,34^ Patients randomized to the control group will receive a complete course of standard antibiotic therapy.^21,33,34^ Patients randomly assigned to the endoscopic therapy group will receive endoscopic retrograde appendicitis therapy (ERAT), which involves advancement of the colonoscope to the cecum, identification of the appendiceal orifice, cannulation of the appendiceal lumen, irrigation, removal of any appendicoliths if present, and stent placement when necessary.^24,27^ Patients will terminate the use of antibiotic therapy once their symptoms are resolved. ^21,33,34^

### Follow-up

The clinical status of patients in both groups will be closely monitored. If serious intraoperative complications cannot be controlled endoscopically, if the patient’s clinical condition deteriorates at any time (e.g., suspected perforation accompanied by progressive infection or peritonitis), or if there is no improvement in the signs and symptoms of appendicitis following 48 hours, appendectomy will be recommended.^12,14,19,26^ Scheduled assessments are performed at baseline and at 24 hours, 48 hours, 1 week, 1 month, 3 months, 6 months, and 1 year following randomization. Each site designates one or more physicians to perform the follow-up assessment evaluation, who cannot be involved in the care of the subjects and must remain blinded to the treatment assignment of each subject.

### Efficacy End Points

The primary end point is the proportion of patients with treatment success at 1 year, defined as resolution of appendicitis following successful completion of initial randomized treatment, and no appendicitis recurrence within one-year follow-up.^12,13,17^ Recurrent appendicitis will be reported by the local investigator, diagnosed based on clinical guidelines.^20,21,33,34^ Primary endpoint events will undergo blinded adjudication by an independent committee.

The secondary end points are:

1. Hospital stays and sick leave, defined as the duration of hospital admissions and sick leave related to appendicitis, appendectomy, or their complications during the first year after randomization;
2. Post-intervention pain scores (Visual Analogue Scale pain score; VAS score range, 0-10; a score of 0 indicates no pain and 10 indicates the worst possible pain) ^12,13,17^ at 48 hours, 1 week, and 1 month after randomization;
3. Post-intervention quality of life assessed using the European Quality Five-Dimension questionnaire at 1 month, 3 months, 6 months, and 1 year after randomization^14^;
4. Time to Patient-reported resolution of symptoms, defined as the duration from randomization to patient-reported resolution of symptoms during the initial treatment period^14^;
5. Overall treatment costs within 1 year following randomization.

### Safety End Points

The safety end points are the following:

1. Overall complication rate at 1 year, defined as the proportion of patients with at least one adverse event related to either treatment group during the first year following randomization^12,13,17^;
2. Incidence of adverse events (AEs), defined as any undesirable experience occurring to a subject during a clinical trial, whether or not considered related to the investigational intervention during the first year following randomization;
3. Incidence of serious adverse events (SAEs), as defined by ICH-GCP criteria during the first year following randomization.

### Data Safety Monitoring Board (DSMB)

An independent Data and Safety Monitoring Board (DSMB), comprising 3 experts independent of the overall study statistician, was established to oversee the overall conduct of this trial. Members of the DSMB do not participate in the trial or are affiliated with the study sponsors. The DSMB meets annually and monitors trial progress. The experts in the DSMB review the incidence of SAEs to ensure the safety of enrolled patients. All solicited and spontaneous AEs/SAEs are collected, assessed, reported, and managed. Trial may be stopped for significant safety signals identified by DSMB.

### Sample Size Estimate

We assumed a one-year treatment success rate of 63.0% in the control group based on the pooled published data of the 8 randomized trials.^19^ As a 16.7% absolute difference of the treatment success rate was reported in a retrospective study comparing endoscopic retrograde appendicitis therapy versus antibiotics for uncomplicated appendicitis ^29^, we conservatively estimated a 14% difference between the two groups, which meant that the proportion of treatment success in the ERAT group would be 77.0%. With a two-sided significance level of α= 0.05 and 90% power, a total of 440 patients (220 per group) would be required. Accounting for an anticipated 10% attrition rate, the final target sample size was set at 490 patients (245 per group). All calculations were performed using PASS software (version 21.0; NCSS, LLC, Kaysville, UT).

### Statistical Analyses

The primary effect variable will be estimated with a modified Poisson model, which compares the proportion of patients with treatment success at 1 year between the 2 treatment groups and generates the estimate of risk ratio and its 95% Cl as the measurement of treatment effect. The estimate will be adjusted for age, prior history of appendicitis, baseline VAS score for pain, presence of appendicolith, appendiceal diameter, and time from onset to randomization. ^14,15,35^ The secondary binary outcomes and safety outcomes will be analyzed using modified Poisson models as for the primary endpoint analysis, with the same adjusting method for the covariates listed above used for the primary outcome analysis. For the analysis of time-to-event outcome, the Kaplan-Meier curves will be presented and compared by the log rank test by treatment group and hazard ratio and its 95% confidence interval will be calculated using Cox regression model. Alternatively, competing-risk analysis will be performed using the Fine–Gray subdistribution hazards model, and the subdistribution hazard ratio (sHR) and its 95% CI will be estimated. Ordinal data will be analyzed using generalized odds ratio (GenOR). Continuous secondary outcomes will be analyzed using generalized linear model or win ratio method depending on their distributions.^36^ Adjusted and unadjusted estimates of treatment effects with corresponding 95% CIs will be reported. Missing values for baseline characteristics used in the covariate adjusted analyses and outcomes will be imputed. All analyses will use a 5% 2-sided level of significance. The primary analyses will be based on the intention-to-treat principle. The per-protocol analyses will also be performed as a supplementary analysis. Statistical analyses will be performed using SAS 9.4 and R 4.4.1. The trial results will be reported following the Consolidated Standards of Reporting Trials (CONSORT)^37^ guidelines for reporting randomized trials. All analyses will be detailed in the statistical analysis plan, which will be finalized before the unblinding of the study data.

## Discussion

Conservative treatment with antibiotics has been established as a reasonable alternative to appendectomy for treating uncomplicated acute appendicitis. However, a major dilemma with antibiotic therapy alone is its inability to resolve the underlying cause of appendicitis (appendiceal obstruction), which results in a substantial proportion of patients ultimately requiring appendectomy. ^18,19^ Therefore, this trial aims to explore a novel conservative strategy. To our knowledge, the EASY-APP trial, with a planned enrollment of 490 participants, is the first registered trial to investigate the efficacy and safety of ERAT in this population, aiming to determine whether the endoscopic therapy can improve the one-year treatment success rate compared with the current standard antibiotic therapy.

Nonoperative, appendix-preserving management avoids abdominal surgical trauma, general anesthesia with endotracheal intubation, surgical scars, and long-term adhesive bowel obstruction, ^1,6,7^ while enabling faster recovery in selected patients^12,14^ and preserving the appendix’s putative immunological and gut microbiome reservoir functions^38,39^ as well as its potential utility as a conduit for future reconstructive procedures.^40^ Despite these benefits, conservative treatment with antibiotics alone has significant limitations. It could suppress the infection but does not resolve the underlying cause, such as obstruction.^1,23^ This obstruction leads to mucus accumulation, increased intraluminal pressure, and subsequent vascular compromise, which can progress to ischemia, necrosis, and potentially perforation or abscess formation. The persistent obstruction remains a nidus that can drive disease progression or recurrence.^1,23^ Over the past three decades, studies comparing antibiotic therapy with surgery have shown that while most uncomplicated appendicitis patients can be managed with an antibiotic-first approach, this strategy is limited by high rates of initial failure and long-term recurrence.^9,11-14,16-18^ The APPAC trial reported a 5-year step-up appendectomy rate of 39.1%,^13^ while the CODA trial reported an approximately 40% 1-year appendectomy rate and identified appendicolith as a key risk factor.^14,15^ Patients with appendicoliths are more likely to experience antibiotic treatment failure.^14,15^ Repeated episodes of recurrence impose sustained patient anxiety, repeat hospitalizations, productivity loss, and cumulative antimicrobial exposure, underscoring the urgent clinical need for a more durable organ-preserving strategy.

ERAT is an innovative endoscopic technique that provides etiological treatment, addressing a key limitation of antibiotics alone by directly relieving the pathophysiological causes of appendicitis (intraluminal obstruction), reducing intraluminal pressure, and controlling infection. Theoretically, ERAT combines the non-invasiveness of antibiotic therapy, which avoids external incisions, with the curative potential of surgical intervention. Preliminary clinical studies have suggested that ERAT seems to be a safe and effective conservative treatment option, with approximately 90% of patients avoiding appendectomy within one year. ^25,27,28,30^ In a systematic review and meta-analysis, Pata et al. reported that ERAT achieved index technical success comparable to appendectomy with shorter procedure duration and hospitalization, alongside lower recurrence and progression rates than antibiotics alone and low procedure-related morbidity.^26^ Compared with antibiotics alone, ERAT also demonstrated a favorable safety profile, with procedure-related complications below 2% ^41^. Despite these promising findings, no randomized controlled trial has yet directly compared this endoscopic therapy with antibiotic therapy alone for uncomplicated acute appendicitis, leaving its relative efficacy and safety unclear. In addition, ERAT may offer two additional practical advantages evaluated in EASY-APP: (1) direct colonoscopic inspection of the cecum and appendiceal orifice during index care, which helps exclude occult colorectal or appendiceal neoplasia in older adults managed nonoperatively; and (2) potential reduction in total antibiotic exposure once luminal source control is achieved, aligning with global antimicrobial stewardship goals.^20,22^

To address this evidence gap, we designed the EASY-APP trial as a multicenter, randomized controlled superiority trial. Unlike the APPAC^12,13,17^ and CODA^14^ trials, which used non-inferiority designs comparing antibiotics with appendectomy, EASY-APP directly compares two appendix-preserving strategies, testing whether adding ERAT to conservative care is superior to standard antibiotic therapy alone in treating uncomplicated acute appendicitis. Patients who successfully receive conservative treatment retain their appendix and remain at risk of recurrent appendicitis. Therefore, we adopted the primary outcome definition established in the APPAC trial series ^12,13,17^, which encompasses both initial treatment success and recurrence-free survival.

As demonstrated in previous trials,^12-15,17^ approximately 70% of recurrences occur within the first year after successful initial treatment, supporting a 1-year primary horizon as scientifically rigorous and logistically feasible. Accordingly, the primary outcome of EASY-APP is defined as initial treatment success without recurrence within one year, a choice that balances scientific rigor with feasibility. Our comprehensive assessment protocol captures core clinical outcomes, patient-reported outcomes, resource utilization metrics, and direct medical and indirect societal costs, enabling a holistic evaluation of efficacy, safety, cost-effectiveness, and patient experience. Consistent with the APPAC trial series,^12,13,17^ EASY-APP restricts enrollment to imaging-confirmed uncomplicated acute appendicitis without perforation, abscess, or other acute abdominal conditions to ensure patient safety when performing the two conservative treatments. Furthermore, we excluded patients with active inflammatory bowel disease or a history of intestinal tuberculosis, conditions that may cause deformation of the intestinal lumen or the appendiceal orifice, and compromise the technical feasibility of ERAT. Finally, allowing participating centers to maintain their guideline-concordant local antibiotic regimens will improve trial feasibility and generalizability of the findings.

We acknowledge limitations in the current trial. First, the treatment assignment is open label, which may lead to potential assessment bias in some of the secondary outcomes. However, independent and blinded adjudication of the primary outcome assessment at 1 year is used. Independent core laboratory adjudication of imaging results with readers blinded to treatment assignments will also be conducted. Second, this study excludes patients with a history of intestinal tuberculosis to reduce the risk of intubation failure, which might introduce possible selection bias when enrolling patients. Third, the sample size of our trial was based on the results of a respective trial of modest sample size, with a risk difference of 16.7%. The present trial was designed with the risk difference of 14% in the primary outcome. Although our treatment effect calculation may have been overestimated, the sample size of this study is by far the largest of similar research to date.

## Conclusion

The EASY-APP trial will provide pivotal data to assess the efficacy and safety of the endoscopic therapy in treating patients with uncomplicated acute appendicitis. By comparing this innovative, etiology-directed endoscopic approach with standard conservative treatment, the trial has the potential to establish a novel strategy for treating one of the world’s most common acute abdominal emergencies, offering a promising conservative treatment option for patients with uncomplicated acute appendicitis who would like to avoid appendectomy.

## Data Availability

All data produced in the present study are available upon reasonable request to the authors

## Acknowledgments

None.

